# Remote Patient Monitoring for Chronic Heart Failure in a Safety Net Hospital System: A Propensity Matched Cohort Study using Real World Data

**DOI:** 10.64898/2026.12.15.26370601

**Authors:** Laurel O’Connor, Biqi Wang, Michael Hall, Zehao Ye, Binoy Shah, Gregory Cohan, Eric Alper, David McManus, Tracey Wilkie, Jonna Dube, Caitlin McEachern, Jeanne Shirshac, John Broach, Apurv Soni

**Author notes:** John Broach and Apurv Soni contributed equally. **Institutional review board approval and informed consent: This study was reviewed by UMass Chan IRB and approved with waiver of informed consent for analysis of retrospective Electronic Health Records Data (IRB study #H00021909)**.

## Abstract

**Background:** Chronic heart failure is a leading cause of morbidity and mortality, driving a critical burden of emergency department visits and hospitalization. Real world evidence on the effectiveness of remote patient monitoring (RPM) programs for chronic heart failure (HF) is mixed.

Health-system deployments that integrate monitoring, triage, and escalation may affect acute service utilization and hospital readmissions.

**Objective:** To evaluate associations between HF RPM participation and subsequent emergency department (ED) visits, hospitalizations, length of stay (LOS), and readmissions.

**Methods:** *Design, Setting, and Participants:* Retrospective cohort at UMass Memorial Health using electronic health record and RPM data. Patients with HF eligible for RPM were included; the control pool comprised non-enrolled HF patients. After exclusions for missing covariates, there were 413 RPM participants and 20,271 controls; full matching targeted the average treatment effect on the treated (ATT).

*Exposure:* Enrollment in a health system RPM service (nurse monitors review alerts on business days and escalation to the Primary care provider (PCP) via EHR or to-system RPM service (nurse monitors review alerts on business days and escalation to the PCP via EMR or to after-after-hours answering service when indicated), adapted from the Brook Health RPM protocol.

*Main Outcomes and Measures:* Any ED visit or any inpatient admission in the year after index date; 30-day and 90-day readmissions; inpatient LOS. Outcomes were assessed using weighted logistic regression with covariate adjustment after full matching on age, sex, race, Hispanic ethnicity, Charlson Comorbidity Index (unweighted), and preindex utilization; average marginal effects were also estimated.

**Results:** In unmatched data, post-index event rates were 23.7% versus 25.6% for any ED visit, 30.3% versus 34.3% for any inpatient admission, 19.6% versus 18.3% for 30-day readmission, and 26.4% versus 23.4% for 90-day readmission in RPM versus controls. In matched, adjusted analyses, RPM was associated with lower odds of any inpatient admission (OR 0.73; 95% CI 0.62-0.87; p<0.001), any ED visit (OR 0.74; 95% CI 0.60-0.92; p=0.007), 30-day readmission (OR 0.79; 95% CI 0.63-0.99; p=0.048), and 1-year mortality (OR 0.49; 95% CI 0.32-0.72; p=0.001). There was no significant difference in any 90-day readmission or hospital LOS.

**Conclusions and Relevance:** HF RPM participation was associated with lower acute care utilization and readmissions over 1 year. Mean LOS did not differ. These findings support continued evaluation of RPM services and disease-specific workflows within integrated care models.

**Key Points:** *Question:* Is remote patient monitoring (RPM) for chronic heart failure (HF) associated with lower acute care utilization and readmissions in routine care?

*Findings:* In a propensity-matched cohort at UMass Memorial Health, RPM participation was associated with lower odds of inpatient admission (odds ratio [OR] 0.73; 95% CI 0.62-0.87), ED visits (OR 0.74; 95% CI 0.60-0.92), and 30-day (OR 0.79; 95% CI 0.63-0.99) and 1-year mortality (OR 0.49; 95% CI 0.32-0.72) during the post-index year. Hospital length of stay did not differ.

*Meaning:* In this health system, a nurse-monitored RPM service was associated with fewer acute care encounters after enrollment, while institutional length of stay was unchanged.

## Introduction

Chronic heart failure (HF) is marked by significant morbidity and mortality, representing one of the most frequent causes of hospitalization among adults.^1,2^ Patients living with HF are vulnerable to frequent exacerbations, which drive emergency department (ED) visits, hospital admissions, and increased health care costs.^1,2^ Early identification and intervention of worsening symptoms is paramount for mitigating adverse events and improving outcomes; however, the burden of disease and limitations in office-based supervision make consistent monitoring a persistent challenge in real-world practice.^3-5^

Remote patient monitoring (RPM) technologies have emerged as promising tools to bridge this gap in outpatient surveillance.^6^ RPM allows for the timely collection of patient-reported symptoms and physiologic data in the home, enabling care teams to detect clinical deterioration early and intervene before severe exacerbation occurs. Evidence regarding the effectiveness of RPM programs for HF remains mixed, with variations in program design, adherence, and integration into broader care pathways influencing their impact.^6-8^ Critical to the success of RPM interventions are systems that integrate monitoring with triage and escalation protocols.^6-8^

Given the need to optimize HF care, rigorous evaluation of integrated RPM models is essential. The UMass Memorial Health (UMMH) HF RPM program uses nurse monitoring and standardized escalation to clinicians. In this study, we evaluated the association between participation in an HF RPM program and acute care utilization. By leveraging electronic health records (EHRs) and RPM data from a real-world cohort, this work aims to provide insights into the potential for RPM, complemented by disease-specific workflows within integrated care models, to improve outcomes for patients with HF.

## Methods

### Setting, Cohort, and Exposure

We utilized EHR data linked with RPM program data from UMMH. The cohort included patients with HF eligible for RPM: the RPM group comprised 413 enrolled patients; 20,271 eligible patients who did not enroll served as the control (Figure 1). The dataset included index dates from October 2023 to August 2025. Patients were eligible for enrollment if they had an EHR-documented diagnosis of HF (Definitions see Supplementary Table 1), were aged >18 years, and referred for monitoring by a treating clinician. This study was reviewed by UMass Chan IRB and approved with waiver of informed consent for analysis of retrospective Electronic Health Records Data (IRB study #H00021909).

**Figure 1.**
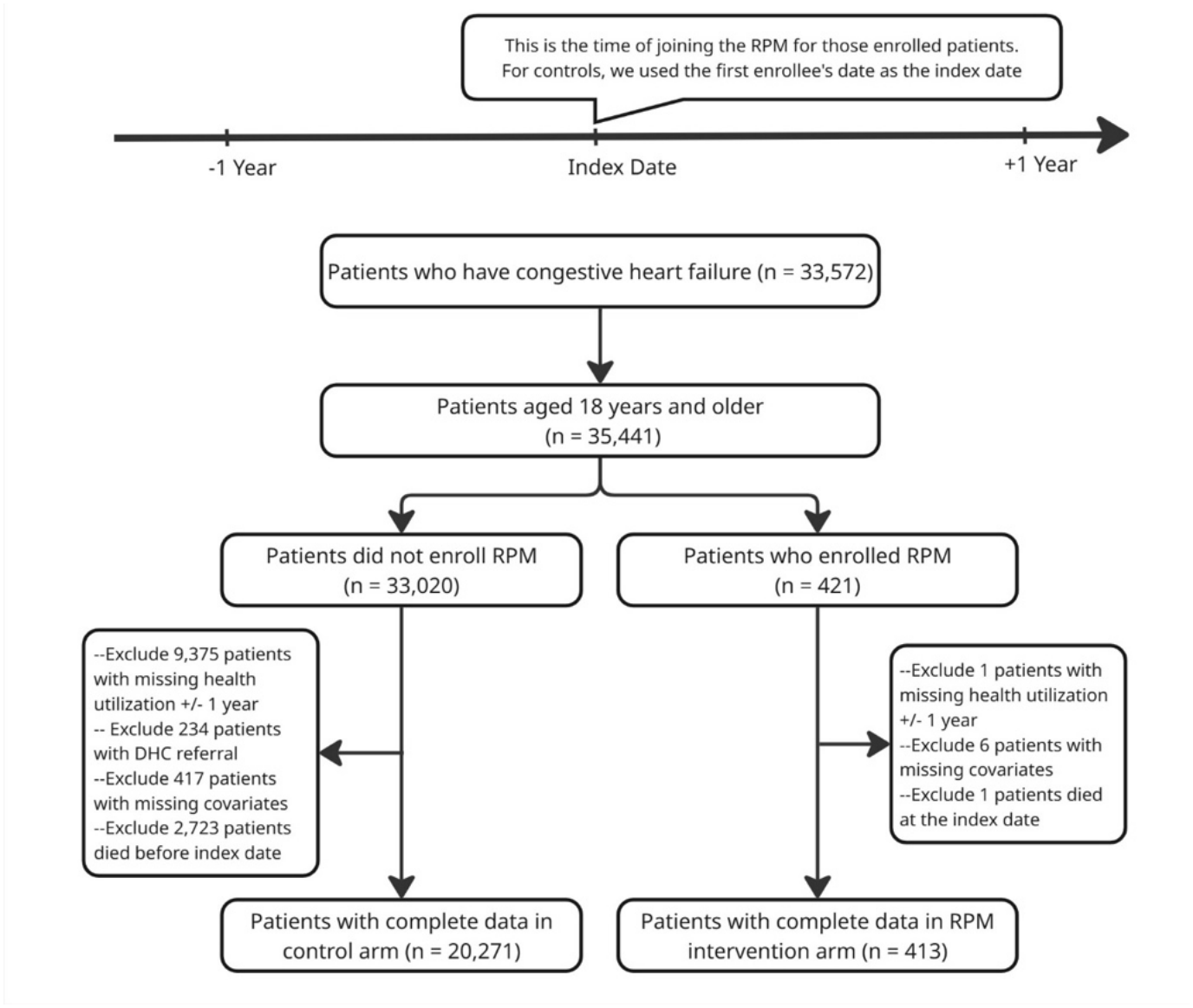
CONSORT Diagram of RPM and control group.

The RPM program operated under a protocol that included structured patient education, nurse monitoring of physiologic data and symptoms during business hours, and EHR-based communication with clinicians concerning abnormal biometric signals (parameters see Supplementary Table 2). Alerts outside business hours were routed through the cardiology answering service for triage.

### Outcomes

The primary clinical outcomes were any ED visit or any inpatient admission during the 1-year post-index period. Secondary outcomes were 30-day and 90-day hospital readmissions within the post-index year and inpatient length of stay (LOS). Outcomes and pre-index utilization were derived from structured EHR data abstracted using the common data model (OMOP).

### Covariates and Matching

We estimated propensity scores using logistic regression that included age at the index date, sex, race, ethnicity, unweighted Charlson Comorbidity Index (CCI), and pre-index ED, inpatient, and outpatient encounters. We then performed optimal full matching targeting the average treatment effect on the treated (ATT).^9^ All 20,684 observations were retained with weights, yielding an effective matched control sample size of 636.12. Post-matching covariate balance was adequate by standardized mean differences.

### Statistical Analysis

Primary analyses used weighted multivariable logistic regression with robust standard errors and covariate adjustment for binary outcomes, reporting adjusted odds ratios with 95% confidence intervals (CIs). We estimated average marginal effects and ratios of means where applicable. Linear and quantile regression models were used to assess LOS and difference-in-differences changes in encounter counts. Analyses were conducted in R 4.3.3 using the *MatchIt* and *marginaleffects* packages.

## Results

Among 20,684 patients in the sample (413 participants and 20,271 controls), the mean age was 69.9 years in participants and the matched controls; 44.1% of participants and 46.0% of matched controls were female. Table 1 summarizes sample characteristics with and without matching. The unweighted CCI averaged 4.70 among participants and 4.68 among matched controls. Pre-index utilization was well balanced after matching. Unmatched controls had lower comorbidity (CCI 3.14 versus 4.70) and substantially lower pre-index utilization than RPM enrollees.

**Table 1.** Baseline Sample Characteristics.

| **Characteristic** | **RPM enrolled (n=413)** | **Controls unmatched (n=20,271)** | **Controls matched, weighted (ESS≈636)<sup>a</sup>** |
|---|---|---|---|
| Age, mean (y) | 69.89 | 69.78 | 69.89 |
| Female, % | 44.07 | 43.82 | 46.02 |
| Race White, % | 90.80 | 87.08 | 90.35 |
| Race Black, % | 2.91 | 4.20 | 2.58 |
| Race Other, % | 6.30 | 8.72 | 7.07 |
| Hispanic ethnicity, % | 6.54 | 7.88 | 7.26 |
| Charlson Comorbidity Index (unweighted), mean | 4.70 | 3.14 | 4.68 |
| ED visits in prior year, mean | 1.05 | 0.46 | 1.04 |
| Had ED visits in prior year, % | 42.4 | 25.4 | 35.6 |
| Inpatient admits in prior year, mean | 1.05 | 0.62 | 1.20 |
| Had inpatient stay in prior year,% | 48.2 | 32.9 | 52.3 |
| Outpatient visits in prior year, mean | 101.21 | 56.47 | 105.81 |

<sup>a</sup>Matched control values are weighted means or proportions from optimal full matching; effective sample size (ESS). Balance statistics and sample sizes are provided in the R output.

In the post-index year, unmatched participants versus unmatched controls had 23.7% versus 25.6% with any ED visit, 30.3% versus 34.3% with inpatient admission, 19.6% versus 18.3% with a 30-day readmission, and 26.4% versus 23.4% with a 90-day readmission. LOS was 6.28 versus 6.70 days (no significant difference).

Table 2 summarizes the sample’s clinical outcomes. In adjusted, weighted analyses, RPM participation was associated with lower odds of (1) any inpatient admission (OR 0.73; 95% CI 0.62–0.87), (2) any ED visit (OR 0.74; 95% CI 0.60–0.92), (3) 30-day readmission (OR 0.79; 95% CI 0.63–0.99), and (4) 1-year mortality (OR 0.49; 95% CI 0.32-0.72). RPM participation was not significantly associated with any 90-day readmission (OR 0.83; 95% CI 0.69–1.00), mean LOS (difference, −0.91 days; 95% CI −2.48 to 0.66), and cumulative LOS differences were similarly nonsignificant. In difference-in-differences analyses, the pre- to post-index change in inpatient admissions was lower among RPM participants (−0.36 admissions; 95% CI −0.53 to −0.20).

**Table 2.**
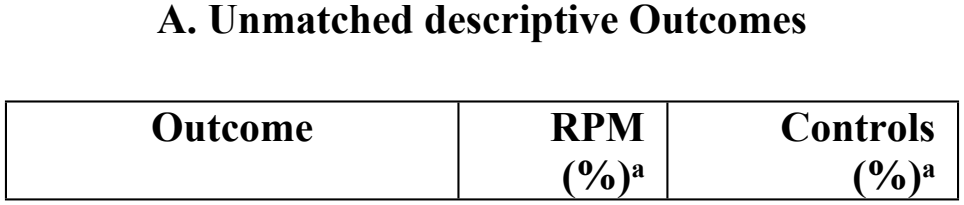
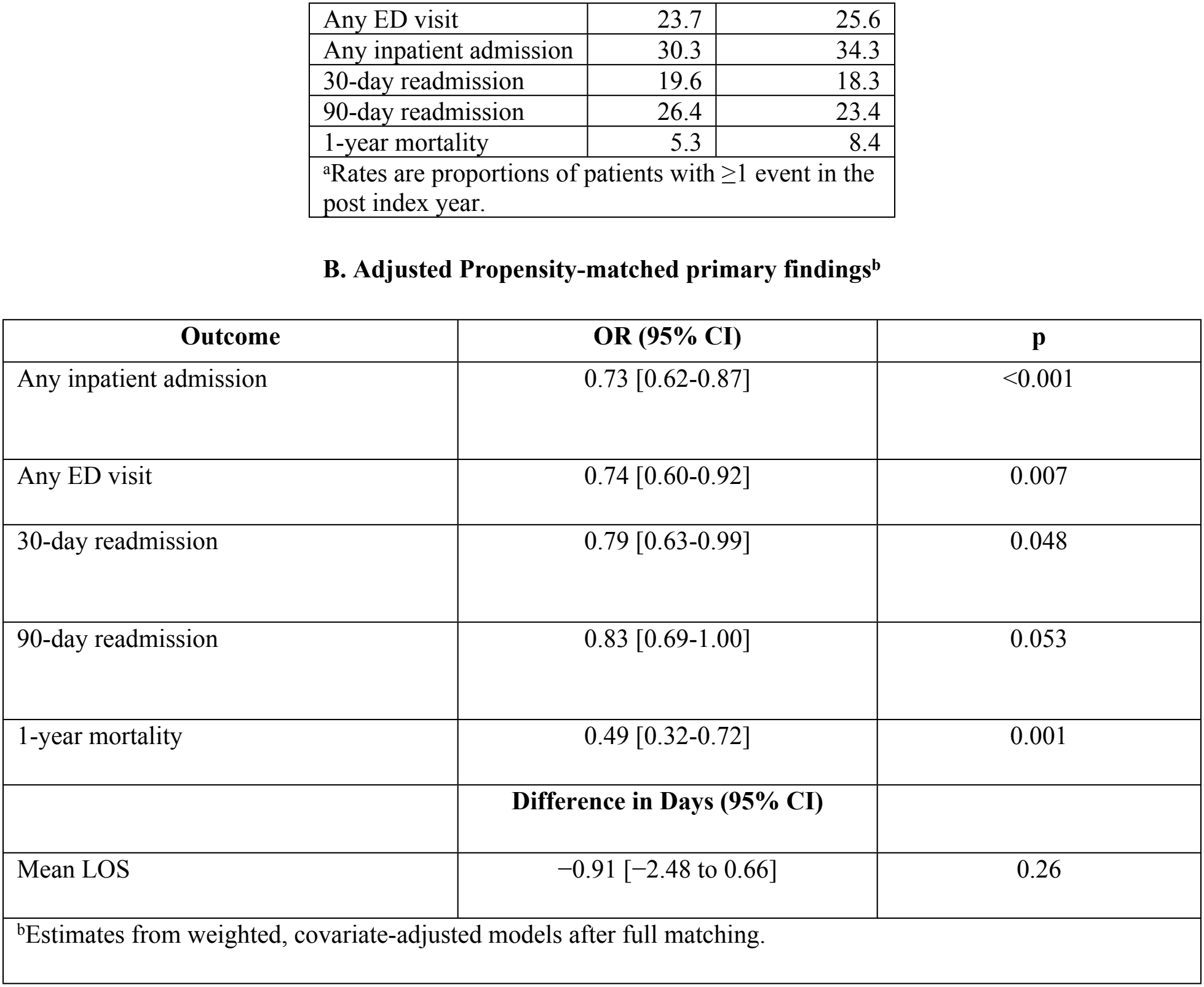
Subject outcomes during the 1-year post index period.

| **A. Unmatched descriptive Outcomes** |  |  |
| **Outcome** | **RPM (%)<sup>a</sup>** | **Controls (%)<sup>a</sup>** |
|---|---|---|
| Any ED visit | 23.7 | 25.6 |
| Any inpatient admission | 30.3 | 34.3 |
| 30-day readmission | 19.6 | 18.3 |
| 90-day readmission | 26.4 | 23.4 |
| 1-year mortality | 5.3 | 8.4 |
| **B. Adjusted Propensity-matched primary findings<sup>b</sup>** |  |  |
| **Outcome** | **OR (95% CI)** | **p** |
| Any inpatient admission | 0.73 [0.62-0.87] | <0.001 |
| Any ED visit | 0.74 [0.60-0.92] | 0.007 |
| 30-day readmission | 0.79 [0.63-0.99] | 0.048 |
| 90-day readmission | 0.83 [0.69-1.00] | 0.053 |
| 1-year mortality | 0.49 [0.32-0.72] | 0.001 |
|  | **Difference in Days (95% CI)** |  |
| Mean LOS | −0.91 [−2.48 to 0.66] | 0.26 |

<sup>a</sup>Rates are proportions of patients with ≥1 event in the post index year.
<sup>b</sup>Estimates from weighted, covariate-adjusted models after full matching.

## Discussion

In this real-world cohort of patients with HF, participation in a health system-embedded RPM program was associated with meaningful reductions in acute care service utilization. After balancing covariates using optimal full matching, RPM participants had lower odds of ED visits, admissions, and 30- and 90-day readmissions compared with matched controls. These findings suggest that integrating structured remote physiologic and symptom monitoring with nurse triage and standardized clinician communication may help identify early decompensation and facilitate intervention, preventing progression to severe exacerbations requiring emergency or inpatient care.

The observed reduction in acute care utilization aligns with the conceptual framework that monitoring, early detection, and timely escalation are critical levers for improving outcomes in patients living with HF. ^3, 5^ The RPM model evaluated in this study incorporated several features that may explain its effectiveness, including patient education, clinical review of biometric data, and streamlined communication pathways to managing clinicians.^8^ These intervention components likely supported responsive outpatient management and earlier clinical engagement during acute exacerbation of disease. Additionally, the RPM program may have augmented patient self-efficacy, engagement with self-management, and adherence.^8, 10^ The difference-in-differences analyses reinforce this mechanism, showing that RPM participants experienced a larger reduction in inpatient admissions from pre- to post-index compared with controls, consistent with a temporal effect of program participation.

Despite the large sample and matching approach, this study has limitations. Enrollment was based on clinician referral, introducing selection bias. While propensity score matching reduced confounding, unmeasured factors may still influence treatment assignment or outcomes. The concordance of multiple adjusted estimators strengthens internal consistency, although average marginal ratios for 90-day readmission were borderline. Nonetheless, these findings contribute important evidence supporting the value of comprehensive RPM programs embedded within health systems, particularly those with wrap-around services such as structured pathways for escalation.

Within an integrated care model, RPM paired with nurse triage and escalation pathways may reduce acute care utilization for HF. Future work should consider integrating streamlined medication and HF management protocols, ideally in pragmatic trials with effectiveness, implementation, and cost endpoints. As health systems explore scalable strategies to improve heart failure care, RPM models that combine continuous data monitoring with integrated clinical response mechanisms may offer a promising approach to reducing avoidable acute care use and improving disease management.

## Data Availability

Data Availability Statement
Code and models are available from the corresponding author upon request. Due to medical center restrictions, we are unable to freely distribute WSI. Interested investigators may contact the corresponding author to initiate a data use agreement.

---

**Supplementary Table 1.** Congestive Heart Failure (HF) Concept ID*.

| **Concept Name** | **Concept ID** |
|---|---|
| Systolic heart failure | 443580 |
| Right ventricular failure | 4273632 |
| Right heart failure secondary to left heart failure | 4195785 |
| Restrictive cardiomyopathy | 4190773 |
| Nutritional and metabolic cardiomyopathies | 320122 |
| Neonatal cardiac failure | 4172864 |
| Malignant hypertensive heart disease with congestive heart failure | 316994 |
| Left heart failure | 439846 |
| Hypertensive heart failure | 444101 |
| Hypertensive heart disease with congestive heart failure | 314378 |
| Hypertensive heart and renal disease with both (congestive) heart failure and renal failure | 439694 |
| Hypertensive heart and renal disease with (congestive) heart failure | 439696 |
| Hypertensive heart AND chronic kidney disease with congestive heart failure | 44782728 |
| High output heart failure | 4004279 |
| Heart failure | 316139 |
| Generalized ischemic myocardial dysfunction | 4110961 |
| Dilated cardiomyopathy secondary to alcohol | 318773 |
| Dilated cardiomyopathy | 4163710 |
| Diastolic heart failure | 443587 |
| Congestive rheumatic heart failure | 315295 |
| Congestive heart failure | 319835 |
| Combined systolic and diastolic dysfunction | 40482727 |
| Chronic systolic heart failure | 40479192 |
| Chronic right-sided heart failure | 4014159 |
| Chronic heart failure | 444031 |
| Chronic diastolic heart failure | 40479576 |
| Chronic congestive heart failure | 4229440 |
| Chronic combined systolic and diastolic heart failure | 44782719 |
| Cardiomyopathy associated with another disorder | 320746 |
| Cardiomyopathy | 321319 |
| Cardiac asthma | 4215802 |
| Biventricular congestive heart failure | 4242669 |
| Benign hypertensive heart disease with congestive cardiac failure | 439698 |
| Acute systolic heart failure | 40480603 |
| Acute right-sided heart failure | 4233424 |
| Acute on chronic systolic heart failure | 40480602 |
| Acute on chronic right-sided congestive heart failure | 37309625 |
| Acute on chronic diastolic heart failure | 40481043 |
| Acute on chronic combined systolic and diastolic heart failure | 44782733 |
| Acute diastolic heart failure | 40481042 |
| Acute combined systolic and diastolic heart failure | 44782718 |

\*The concept ID is from the CONDITION\_OCCURENCE table under OMOP Data Model by the Systematized Nomenclature of Medicine—Clinical Terms (SNOMED CT) Vocabulary

**Supplementary Table 2.** Congestive Heart Failure (HF) Physiologic Alarm Parameters for nurse intervention.

| **Parameter** | **Upper Threshold** | **Lower Threshold** |
|---|---|---|
| Systolic Blood Pressure | 180 mm Hg | 90 mm Hg |
| Diastolic Blood Pressure | 105 mm Hg | 50 mm Hg |
| Weight | 2 lbs gain/day<br>5 lbs gain/week | NA |

